# From the computer lab to the clinic: a packaging approach for lifecycle management of AI clinical decision support tools

**DOI:** 10.64898/2026.12.07.26369834

**Authors:** Robert C. Free, Nicholas Ifeajika, Gregory Maniatopoulos

**Affiliations:** School of Computing and Mathematical Sciences, University of Leicester, Leicester, LE1 7RH; NIHR Leicester Biomedical Research Centre, Leicester General Hospital, Gwendolen Road, Leicester LE5 4PW; Centre for Healthcare Innovation, Policy and Management, University of Leicester, Leicester, LE1 7RH; Applied Research Collaboration East Midlands, National Institute for Health and Care Research, Leicester, UK

## Abstract

**Objectives:** Despite their potential to address many challenges facing healthcare, a limited number of algorithmic and artificial intelligence-based clinical decision support tools (AI-CDS) have been deployed in clinical practice. Technical reasons for this extend beyond model development, across evaluation, integration, deployment and post-deployment monitoring. This study explores how a software-driven ‘packaging’ approach could reduce technical barriers to implementation.

**Methods:** A prototype software tool was developed to demonstrate and evaluate the packaging approach, incorporating a tiered serialisation and reconstruction methodology. An exemplar package for AI-CDS was created alongside a synthetic data set to evaluate the technical feasibility.

**Results:** Based on existing standards, a package design which can incorporate and manage information and evidence collected across the AI-CDS translational lifecycle was created. Its technical feasibility was demonstrated using the prototype tool. The exemplar AI-CDS package was successfully reconstructed and evaluated across different computational environments using the synthetic data set.

**Discussion:** Extrapolating the approach into a software-driven framework could enable information generated during tool development and evaluation to be reused or updated during subsequent stages. Mapping the proposed framework against recognised requirements for healthcare AI implementation identified multiple domains it could support including provenance, validation, explainability, monitoring, model governance and regulatory evidence generation.

**Conclusion:** This study demonstrates the feasibility of a packaging approach and explores its potential for reducing technical and implementation barriers that currently limit adoption of AI-CDS. However, further development and subsequent evaluation would be required to determine whether the approach would improve clinical implementation.

**What is already known on this topic?:**

- Despite substantial advances in algorithmic and AI-based clinical decision support (AI-CDS), adoption within routine healthcare remains limited.
- Multiple technical barriers exist across validation, governance, implementation and deployment, with integration challenges representing a major obstacle.
- Existing approaches provide guidance for development, evaluation, reporting and documentation but most information and evidence required across the AI-CDS translational lifecycle is managed across documents, software records and systems.

**What this study adds:**

- Introduces a conceptual design for AI-CDS packages that encapsulate the information required to setup, evaluate and execute an AI-CDS tool.
- Demonstrates the feasibility of the packaging concept through a prototype implementation.
- Shows how a software-supported framework based around AI-CDS packages could underpin activities across research, evaluation, validation and implementation.

**How this study might affect research, practice or policy:**

- Demonstrates that a package-based approach is technically feasible for representing and managing AI-CDS tools.
- Suggests a mechanism for improving consistency and reproducibility across the AI-CDS translational lifecycle whilst reducing implementation burden.
- Provides a foundation for a future framework that could support regulatory evidence generation, monitoring, explainability, model governance, data drift detection and deployment across healthcare organisations with differing levels of digital maturity.

## INTRODUCTION

Algorithmic and artificial intelligence based clinical decision support tools (AI-CDS) have been shown to facilitate optimised and standardised care, support more individualised clinical-decision making and improve key aspects of care delivery and patient outcomes [1–3] and are increasingly being positioned as the solution to many of the challenges facing healthcare. However, the proportion of tools which make it from lab to clinic is limited [4]. While there are multiple reasons for this, including challenges related to ethics, liability and regulation, workforce, social factors, and patient safety, the technological evaluation, implementation and post-deployment monitoring of such tools remain key barriers [5].

The real-world implementation of the algorithmic / artificial intelligence (AI) models underpinning AI-CDS is completely different from the lab development of these models. Not only is there a need to deal with things like real-time data feeds (compared to static data sets) but models often need to be isolated and then integrated into bespoke software tools to support running models and presenting outputs appropriately. These tools must also meet appropriate regulatory and interoperability standards [6]. Despite funding initiatives [7], many tools do not progress beyond the pilot phase due to the above integration and compliance challenges and the technical difficulty of deploying AI and algorithms in an interoperable way [8]. This results in AI-CDS tools being deployed as external web applications, using dashboarding tools such as RShiny or Streamlit [9], compounding the issue for multiple reasons. Poor interoperability with electronic patient records mean that healthcare workers must navigate different systems, adding administrative and workload burden, and clinician fatigue leads to potential risks to patient safety and increased healthcare costs [10]. Additionally, manual transcription of data into these tools takes time and resources away from patient care and can lead to transcription errors, which in turn can result in incorrect predictions [11]. Moreover, complex AI models often require multi-modal data (e.g. images, observational, time-series) or access to data from real-time data feeds, which can be challenging, if not practically impossible, in the absence of integration between AI-CDS tools with existing health systems [9]. Underpinning these issues are wider ethical and regulatory concerns from entering patient-level data into external tools, particularly where these systems are not hosted within secure NHS infrastructure. Under GDPR and NHS guidance (e.g., the DSP Toolkit [12] and Caldicott Principles), such data sharing may constitute a serious compliance risk unless explicit safeguards are met. Despite ongoing regulatory efforts to tackle these challenges by reducing barriers to adoption and developing more light-weight regulation [13] significant challenges remain to the implementation of responsible and trustworthy AI-CDS tools.

A range of approaches have been developed to address the above issues and improve the rigour and translation of clinical AI. General AI frameworks such as CRISP-ML(Q) [14] provide a broad approach to AI model development and implementation, while clinical AI frameworks provide guidelines for specific aspects of responsible development, evaluation and translation. For instance, CONSORT-AI manages performance of AI models in clinical trials [15], SPIRIT-AI handles interventional trials [16] and DECIDE-AI supports clinical evaluation of AI-based CDS [17]. Additionally, structured documentation approaches such as model cards [18], can improve transparency by recording key information about model development, performance, intended use and limitations.

While existing approaches are important for trustworthy clinical AI, they predominantly describe information that should be documented, activities that should be undertaken, or provide assessment criteria. Most of the evidence and information required across the translational lifecycle of an AI-CDS tool is manually collated and managed across separate documents, software records and systems. Accordingly, this creates an opportunity for a complementary software-supported approach in which models, workflows, provenance, evaluation records and other lifecycle information could be represented and managed together.

Here we explore an approach in which an AI-CDS tool is represented as a software-manageable ‘package’ containing, or referencing, the information and computational components required for its set up, evaluation and execution. The intention is not to replace existing development, reporting, evaluation or interoperability standards, but to provide a computational means through which this can be managed and supported across different stages of the AI-CDS translational lifecycle. We present the conceptual design, demonstrate its technical feasibility using prototype software and consider how a package-based framework could support the broader evaluation, implementation and lifecycle management of AI-CDS tools.

## METHODS

### From AI-CDS workflows to packages

The objective of this study was to investigate the potential of a packaging approach for AI-CDS. To this end for our prototype software tool we needed an underpinning AI-CDS workflow format which could not only support inclusion of logic and associated information but could also be adapted into a package. Our previous work, Embeddable AI and State-based Understandable Logic (EASUL) was an ideal candidate for this as it was based on the concept of AI-CDS data-driven plans [19]. These plans define a data-driven workflow: a series of determinative and connected steps which embed algorithms of different modalities, varying from simple score-based algorithms and logical (if/then) comparisons to statistical and AI models, which when executed (e.g. with input data from sources) determine the specific patient journey. Further benefits of EASUL are that it supports pre-calculation of metadata representing performance measures and explainability metrics/visualisations, lending itself to the inclusion of such metadata in packages. Although by default the plans are built using Python objects, it was straightforward to extend the approach, so these were instead represented as data structures (e.g. JSON).

### Selection of a packaging system

Multiple approaches were considered as the basis for the underlying packaging system, but the Research Object Crate (RO-Crate) standard [20] was chosen as it provides metadata and provenance capabilities required for lifecycle management, based on schema.org definitions. Furthermore, RO-Crates support both embedded and externally referenced resources representing both data and processes. This allows packages to store workflow configurations, AI model definitions/references, data sets and the pre-calculated visualisation metadata mentioned above. In addition, RO-Crates are well supported through a software developer community effort which creates and maintains software libraries for working with them [21]; indeed, our approach is underpinned by the existing ro-crate-py Python library. While our prototype uses EASUL plans, the underlying RO-Crate based package design is not dependent on a specific workflow representation and could support alternatives.

### Development of a prototype packaging tool

A prototype packaging tool was created to manage packages based on the design described in Results. As described, it uses the RO-Crate format as its backbone, with EASUL-based plans as a workflow and storage of final packages as ZIP archives. Within the archive the EASUL plans are output in a human-readable JSON format with appropriate serialization of nested components into separate files. The packages hold the entirety of the EASUL plan including definitions of sources, potential custom-code and algorithm/AI model weights. The loading process reconstructs the supported elements of a packaged plan. The serialization and reconstruction mechanism uses a tiered rule-based approach to support persistent packages and minimises loss of information. For simple data structures which do not involve any code such as EASUL entities, dictionaries and lists, the data is converted into and out of a JSON format with use of simple types (e.g. int, float, boolean). Components that can be represented parametrically (such as regression models) can be stored as human-readable coefficients rather than in a binary form. But for more complex machine learning/AI models it is necessary to store a binary version of objects. For models created using scikit-learn this is achieved using skops [22] where supported.For Python objects which are not supported by other mechanisms, cloudpickle [23] is used. Packages also contain a manifest of the original Python environment which can be used to support its restoration.

### Created CAP exemplar package

The exemplar package was created as an EASUL plan. This plan includes two algorithms: a risk score based on CURB-65 [24] and an AI model based on a support vector machine architecture [25]. The latter model predicts pneumonia mortality and the plan included visual elements representing performance measures (AUC, precision, recall, sensitivity) as well as interpretable outputs.

### Evaluation of package reproducibility

Basic evaluation of the prototype package is demonstrated across three different operating systems/environments (Linux on Intel Core i7 x86_64, MacOS on Apple Silicon M5 and Windows 11 on Intel Core i3 x84_64) using a synthetically generated data set generated with the Headfake tool [26]. The data set was generated using approximate statistical distributions for relevant clinical variables. It was not intended to establish clinical validity, but rather to provide sufficient variability to evaluate the technical validity of the proposed packaging approach. Using this data set, predictions, explanations, and/or probabilities for the CURB65-score and the mortality model were obtained for each data row and output as a CSV file. Initially this process was carried out with the raw plan (prior to packaging). Then for each environment, the same process was repeated as above, except the algorithms tested were from the reconstructed packages. Values obtained from packages across the different environments were compared to the values obtained from the non-packaged models with proportion of matching numerical values determined within a tolerance level of 10^-6^.

## RESULTS

### Package architecture

Figure 1 shows a design for AI-CDS packages. These are built around a manifest file based on an existing standard (RO-Crate), which supports the integration of provenance, metadata, a clinical workflow and algorithms/AI models. The design is intentionally workflow agnostic, so that any kind of clinical decision support workflow standard could be embedded, although our own EASUL toolkit has been used in this exemplar.

**Figure 1.**
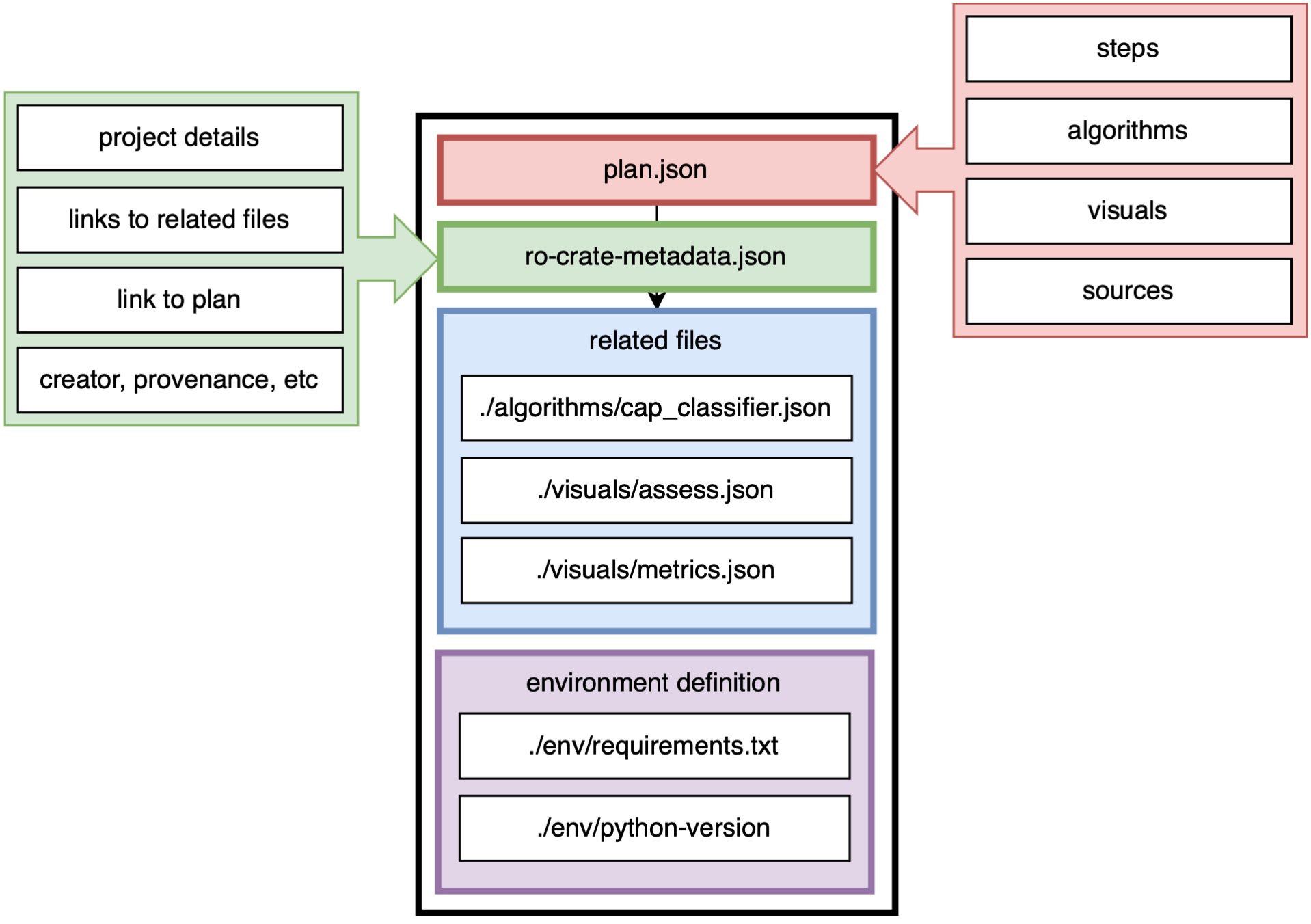
Design for AI-CDS packages. The manifest (green) includes package metadata (description, data created and the creator as well as potential support for more detailed provenance and history). The manifest includes links to the AI-CDS plan (red) and other related files (blue). These files can include AI model definition, visualisation metadata and data sets. The components of the Python environment (purple) are also included.

### Prototype software demonstration

To manage AI-CDS the prototype software enables a specific workflow which can be summarised across five stages as shown in Figure 2.

**Figure 2.**
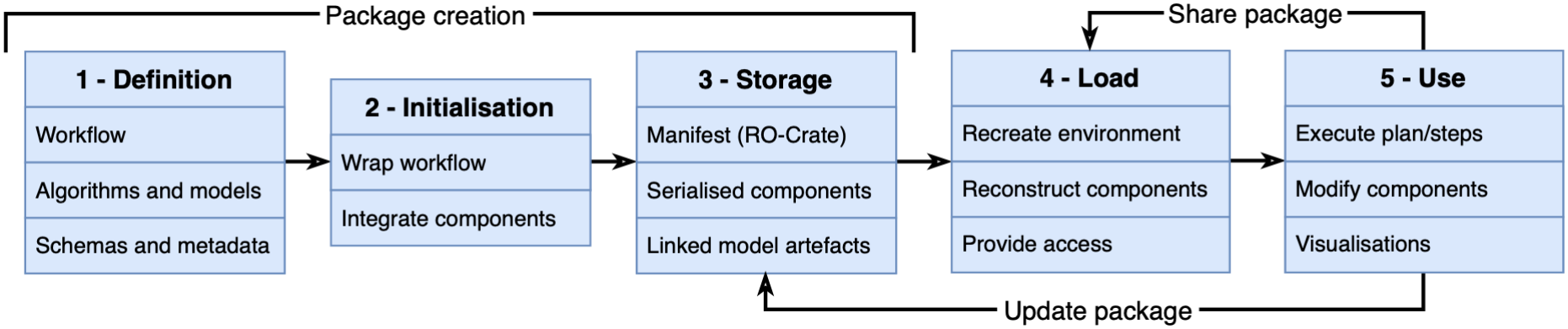
Workflow for prototype software.

For initial package creation it is necessary to follow the first three stages. Initially the AI-CDS tool workflow and its associated computational components are defined (stage 1). In the prototype, workflows are represented by EASUL plans which support a data-driven approach with model-based decision points. Algorithmic or AI models can be pre-trained or trained as part of this process. Plans also support data schemas for algorithms (to assist with definition and validation of data sources) and the integration of visual elements. Once ready, a package is initialised based on the defined plan and basic provenance information (stage 2). The package at this stage is simply a wrapper around a plan but it facilitates all later stages. Finally, the package is stored as a ZIP-based archive based on the design in Figure 1 (stage 3). Where a package includes derived visualization or explainability data, such as performance measure or explainability metrics, these records can be generated and stored without including the source dataset. Supported plan components are serialized using the tiered mechanism described in Methods.

Once a package has been created it can be loaded (stage 4). The prototype supports this at both an environment level and a system level. The former, attempts to recreate the programming environment using the specification contained within the package. The latter, uses the existing programming environment. Upon loading, the package is reconstructed in memory from the files in the archive and made available to the user through their programming environment.

Following loading, the package can be used (stage 5). This involves executing the data-driven plan contained within it or running individual steps in the plan to obtain specific algorithm predictions, or visualisations / explanations. During this stage, components could be modified and persisted back into the package (stage 3) or the package could be shared with another user and loaded into their system (stage 4). Notably, in the prototype, when updating and re-persisting, provenance is limited to simple re-versioning of the package. There is no audit trail maintaining any changes that have been made.

Basic documentation, some executable examples and Jupyter notebooks demonstrating package creation, reconstruction and use are available with the prototype software at https://github.com/rcfgroup/ipso-facto.

### Prototype evaluation

The ability of the prototype software to reconstruct packages and the algorithms they contain was evaluated using synthetic data. As described in the Methods, this first involved creating a package based on an existing AI-CDS plan for community-acquired pneumonia (CAP) comprising the CURB-65 risk score, an SVM mortality model, input schemas and explainable visualisations. The plan was then packaged following stages 1-3 above. The prototype software was evaluated by comparing the package model predictions and model explanations before and after packaging, across multiple computing environments.

For all 1000 synthetic cases, the reconstructed deterministic CURB-65 risk score produced identical scores and classifications across all environments. The reconstructed SVM model similarly produced identical predicted classes and probabilities. Input validation and preprocessing outputs were also equivalent. Model explanation outputs were within a tolerable range of the raw values. While the results demonstrate reproducible reconstruction and execution for the CAP package and the environments tested, we do not claim general portability of models across computing environments.

Table 1 shows the key capabilities of the prototype software which have been demonstrated.

**Table 1.** Capabilities demonstrated using *prototype software and CAP exemplar package*.

| **Capability** | **Outcome within prototype scope** |
|---|---|
| Plan serialisation | CAP plan serialised using the implemented rules |
| Package reconstruction | Supported CAP components reconstructed |
| Model prediction equivalence | Equivalent predictions obtained for predefined test inputs |
| Explainer output equivalence | Equivalent explanations obtained for predefined test inputs |
| Cross-environment use | Demonstrated between three environments tested |
| General model portability | Not established |

## DISCUSSION

The main contribution of this work is the feasibility of the package-based approach, not the prototype software. We demonstrated that an AI-CDS tool comprising a workflow definition and different types of algorithms, data schemas, explanatory outputs and associated metadata can be represented within a standards-based package and subsequently reconstructed and executed across different environments. And while limited to a single exemplar and a restricted set of computational components, the prototype does demonstrate the technical feasibility of the packaging concept.

Even within the scope of this prototype, the package design demonstrates several properties relevant to wider AI-CDS implementation. The use of RO-Crate as a packaging standard and a tiered serialisation approach provide a strong back-bone for others to build upon the approach. Together they could support other workflow representations, references to external algorithms / AI models and richer provenance facilitating greater transparency when training AI models. Additionally, a broad spectrum of non-AI algorithmic models could be supported which are central to many CDS applications (e.g. prescribing, triage, risk scoring) but underserved by many existing approaches [30]. Furthermore, the design would permit filtering of allowed algorithms, enabling a healthcare provider to allow use of simpler algorithms (e.g. logistic regression models represented as easily reviewable human-readable coefficients) but reject more complex ones (e.g. executable code or neural network architectures serialised in binary representations).

More broadly, we argue that many of the activities currently managed through documentation, guidelines and manual processes could be supported computationally across the AI-CDS lifecycle through the proposed packaging approach. Current frameworks, reporting guidelines and approaches such as model cards [18] and software frameworks such as MONAI [27] define activities and related information that should be captured, and provide key infrastructure for developing and deploying some clinical AI solutions based on technologies such as containerisation. However, they do not provide mechanisms to collect information and integrate it into a single computational record. Figure 3 shows how our approach could address this by extending the packaging concept into a framework. This would move packages beyond simple portability or sharing of AI-CDS tools by enabling collection of data across the translational lifecycle. Supporting for instance, governance and audit through provenance; monitoring of declared model performance against current performance; or structured evaluation for regulatory evidence purposes. These records would become part of the AI-CDS tool rather than being maintained separately, improving consistency and reproducibility across the entire AI-CDS lifecycle. Together, these capabilities could facilitate many of the key elements required to support ‘fast track’ dynamic clinical trials proposed for evaluation of AI models, particularly as post-deployment longitudinal monitoring of AI-CDS becomes standard [28,29]. This could also reduce the risk of exacerbating existing health-care inequalities [30] through biased models by identifying these at an earlier stage in the translational lifecycle.

**Figure 3.**
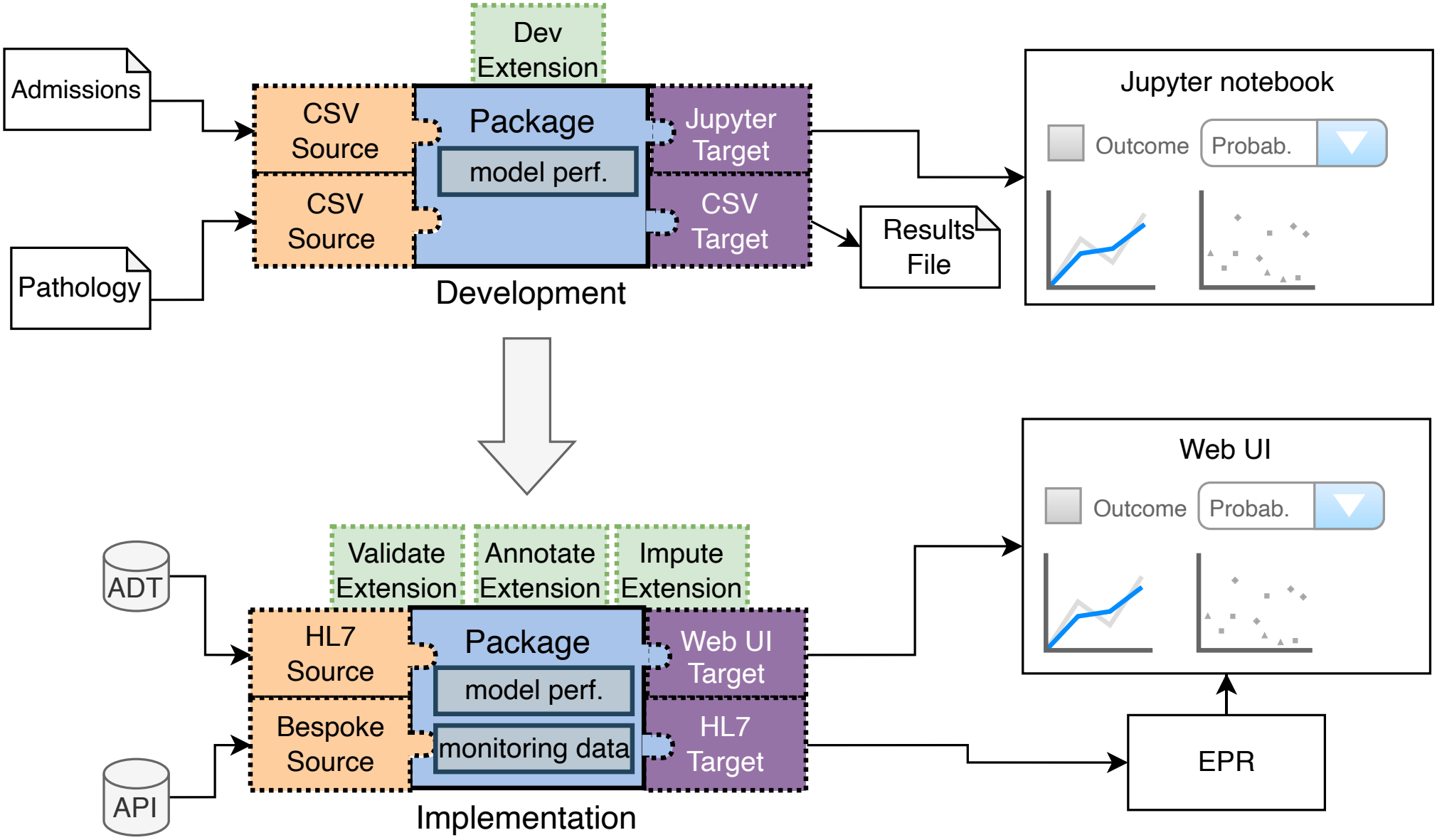
Proposed packaging framework. Such a framework would need to be developed and undergo real-world evaluation. It would support *packages* (blue) attached to adaptors for different types of *data sources* (orange) and *targets* (purple). Different adaptors would be used depending on the stage of the translational lifecycle. *Extensions* (green) would provide additional features which would not be part of the core framework (e.g. development features, data validation, monitoring, imputation, clinical annotation tools) and would update or store *additional information* (grey) in the package at different stages of the lifecycle. In this example, the initial model performance data (model perf.) would be created at the development stage when the package is attached to research datasets. This performance data would be recorded in the package and carried into the implementation stage. At this stage, the package would be attached to real-time data sources and the initial performance data compared with current performance data and updated continuously (monitoring data).

It is important to determine how the envisaged framework could address the practical and technical challenges encountered in the real-world implementation of AI-CDS tools and to what extent. We identified FAIIR-H (Powis 2026), a recent comprehensive assessment of clinical AI implementation and mapped potential framework contributions against domains and constructs identified within it (Table 2). Through this exercise we identified that a packaging-based framework could support myriad requirements across design and development, organisational readiness, deployment and maintenance, and quality and safety. The key features of this framework that would allow it to address so many of these areas is the information persistence described above and the proposed extensibility. Thus, data generated at one stage of the AI-CDS lifecycle could remain associated with a package and be reused or modified at subsequent stages, supported by appropriate plugins. For example, model performance and explainability information generated during development could support subsequent validation, while provenance and performance information accumulated during deployment could contribute to monitoring, governance and regulatory evidence.

Crucially, we cannot demonstrate at this stage that a package-based approach would improve real-world implementation. Establishing this would require further development beyond the current prototype software, followed by evaluation involving clinical, technical, regulatory and organisational stakeholders in operational healthcare environments [31]. This would also necessitate the co-design of a packaging framework with the research and healthcare community, including data scientists, clinicians, IT technicians, policymakers and patients and the public, and demand substantial resources as well as alignment with established technology adoption frameworks, such as NASSS [32].

**Table 2.** Alignment of proposed packaging framework with elements of FAIIR-H (Powis 2026). Themes, domains and constructs come from the FAIIR-H framework. Elements in bold relate to specific requirements identified by the framework which could be addressed by a packaging based approach.

| **Theme** | **Domain/Construct** | **Potential contribution from packaging approach** |
|---|---|---|
| Design and development | Data quality | **Data missingness** or erroneous data dealt with and reported at software level.<br>Adaptors built into packaging approach to handle **heterogeneity and complexity in data structures.** |
|  | Model performance | **Model drift** managed and reported at software level regularly/in real-time.<br>**Robustness** recorded in different settings and distributed in package.<br>Built-in **validation** and recording of performance during use. |
| Design | Adaptability and usability | Integration of visual elements could can support improved **usability** and **adaptability** of AI-CDS tools. In addition, metadata and visualisation related to **interpretability**, **explainability, transparency** and **traceability** can be included as records in a package. |
|  | Regulation | Collection of appropriate information during operation to meet **regulatory frameworks** and ensure **consistency**. Enable **pre-deployment regulatory compliance assessments and post-deployment monitoring**. |
| Organisation and culture | Resources | Software-driven **monitoring of models** and streamlined **maintenance.** |
|  | Financial resources | Provides consistent system for AI-CDS implementation reducing **technical debt.** |
| Readiness | Knowledge | More consistent presentation of AI-CDS tool outputs supporting better **understanding/knowledge of AI overall and the specific model.** |
| Deployment and Maintenance | Integration | Data agnostic and standards-based approach increases **interoperability, compatibility** and improved integration into **workflows.** |
|  | Maintenance | **Sustainability** through standardised, versioned and dated package records. |
| Quality and Safety | Technical errors | Supports continuous monitoring to identify and notify of **technical model errors** early |

## CONCLUSION

Fully realised, a framework based on our approach would allow AI-CDS tools to be represented as software-manageable packages which could support activities across the translational lifecycle. This could provide a consistent computer-driven approach to support evaluation, implementation and lifecycle management, including interpretability and explainability, post-deployment monitoring, and the collection of regulatory evidence. Our prototype demonstrates the technical feasibility of the underlying packaging concept, but further development and real-world evaluation would be required to establish whether such a framework could reduce the technical and implementation barriers that currently limit adoption of AI-CDS.

## Data Availability

All data produced are available online at https://github.com/rcfgroup/ipso-facto

## Acknowledgments

The authors would like to thank Dr Harriet Walter for valuable feedback on the draft manuscript.

## Author Contributions

R.C.F. conceived the research, wrote the draft and contributed to the development of the software. N.I. contributed to the development of the software and packaging approaches. G.M. provided important intellectual contributions and discussion related to implementation in healthcare. All authors reviewed and approved the final submission.

